# Access to safe water or sanitation and gut colonisation with extended-spectrum cephalosporin-resistant *Enterobacterales*: a global ecological analysis

**DOI:** 10.64898/2026.12.21.26371099

**Authors:** Brecht Ingelbeen, Jolinda de Korne-Elenbaas, Katharina Kreppel, Bram Riems

## Abstract

**Background:** Gut colonisation with third-generation cephalosporin-resistant Enterobacterales (3GCR-E) may precede infection and reflects community transmission of antimicrobial resistance (AMR). Inadequate water and sanitation have been associated with AMR, but the service level needed to limit transmission is unknown. We investigated which drinking water and sanitation service levels are associated with lower 3GCR-E colonisation, to inform AMR control interventions.

**Methods and findings:** We linked 125 observations of 3GCR-E colonisation in healthy populations (67,843 participants; 62 countries; 1999–2023) by country, year and setting to WHO/UNICEF Joint Monitoring Programme coverage of five drinking water and sanitation service levels (from surface water or open defecation to safely managed), and to national antibiotic consumption. Bayesian beta-binomial mixed models, adjusted for study year, setting and antibiotic consumption, with random intercepts for country and subregion, estimated adjusted odds ratios (aOR) with 95% credible intervals (CrI) for the population-weighted mean service level and each adjacent-level transition. Median 3GCR-E prevalence rose from 6.7% (interquartile range 2.5–12.1) before 2010 to 22.0% (7.3–50.0) in the 2010s and 34.4% (17.1–43.3) in 2020–2023. Overall, higher population-weighted mean service levels were weakly associated with colonisation (sanitation aOR 0.82 [95%CrI 0.56–1.25], drinking water 0.90 [0.54–1.51]), but shifting 10% of a population from basic to safely managed services was associated with lower colonisation (sanitation 0.79 [0.70–0.90], drinking water 0.86 [0.74–0.99]), or 5.5 and 3.6 percentage-points lower prevalence at a 40% baseline. Transitions between lower service levels, and antibiotic consumption, were not clearly associated. Limitations include the ecological design, imputed safely managed water coverage for some observations, and limited data from Southern Asia.

**Conclusions:** Safely managed sanitation and drinking water, but not improvements between lower service levels, were associated with lower community 3GCR-E carriage. These findings support prioritising safely managed services, the Sustainable Development Goal 6 benchmark, within AMR containment strategies.

## Introduction

Antimicrobial resistance (AMR) is a leading global health threat, associated with an estimated 4.71 million deaths in 2021.[1] A modelling study projected that scaled-up water, sanitation and hygiene (WASH) interventions could avert 247,800 AMR-associated deaths annually in low- and middle-income countries (LMICs).[2] Faecal colonisation with Enterobacterales resistant to third-generation cephalosporins (3GCR-E) in healthy individuals represents a major reservoir for AMR transmission and progression to (bloodstream) infection.[3,4] Two 3GCR-E, *E. coli* and *K. pneumoniae*, are the most frequently reported drug-resistant pathogens underlying bloodstream infections globally, with 3GCR reported in respectively 44.8% and 55.2% of infections.[5] 3GCR *E. coli* alone accounted for approximately 33,100 attributable deaths in 2021.[1] Moreover, Enterobacterales have a central role in AMR gene exchange with other bacteria, largely through mobile genetic elements.[6] The percentage of bloodstream infections due to 3GCR *E. coli* is an indicator of the Sustainable Development Goal (SDG) 3, target 3.d, which monitors progress towards strengthened capacity to reduce and manage national and global health risks.[7] Although gut colonisation by 3GCR-E has risen markedly over the past two decades, the extent to which this trend is attributable to water and sanitation infrastructure or antibiotic use remains unclear.[8,9]

Gut colonisation with 3GCR-E may be associated with WASH through direct and indirect pathways: direct exposure can occur through ingestion of contaminated water or food or, particularly among young children, through mouthing contaminated objects. Indirectly, inadequate WASH may increase the burden of diarrhoeal disease and subsequent antibiotic use, which can cause selection of AMR in the gut.[10] Higher 3GCR-E colonisation has been reported during rainy seasons and in association with poorer sanitation, contaminated drinking water or contact with animal faeces, suggesting WASH-related exposures as source of colonisation.[10–13] However, empirical intervention studies were not able to demonstrate an effect of WASH improvements on colonisation.[14–16] Moreover, heterogeneity in WASH measurement approaches limits cross-study comparisons of the relative impacts of water and sanitation improvements.

SDG 6 aims to ensure the availability and sustainable management of water and sanitation for all, with targets 6.1 and 6.2 focusing on universal access to safely managed drinking water and sanitation services. Progress towards these targets is monitored through standardised estimates from the WHO/UNICEF Joint Monitoring Programme (JMP), which uses service ladders to classify services into levels (five levels for drinking water and for sanitation, three for hygiene). These ladders facilitate harmonised comparison of WASH coverage across countries and years. Whereas the Millennium Development Goals monitored access to improved water sources and sanitation facilities, the SDGs place greater emphasis on the safety and quality of these services, aiming for the top level of the JMP ladders.[17] We linked JMP water and sanitation service levels to 3GCR-E colonisation and antibiotic consumption estimates, to quantify the change in community 3GCR-E colonisation associated with each step up the drinking water and sanitation ladders. By identifying service levels needed to limit 3GCR-E colonisation, we assessed whether progress towards SDG 6 supports community-level AMR control, contributing to the ambitions of SDG 3.

## Methods

### Study design

We conducted an ecological analysis of published data on community 3GCR-E colonisation in samples collected between 1999 and 2023. The unit of analysis was an observation: a prevalence estimate for one study population in a given country and, where reported, urban or rural setting. We linked each observation by country, year and setting to national or setting-specific drinking water and sanitation coverage, and by country and year to national antibiotic consumption. This study is reported following the Strengthening the Reporting of Observational Studies in Epidemiology guideline (S1 STROBE Checklist).

### Study identification and inclusion

We identified community-based cross-sectional or cohort studies reporting prevalence of 3GCR-E in stool or rectal swab samples of healthy, non-hospitalised adults or children through two steps: First, we extracted eligible primary studies from four published systematic reviews reporting on 3GCR-E faecal carriage in community populations.[8,18–20] We selected these systematic reviews because together they offer complementary coverage of studies reporting community colonisation: two global reviews reporting studies of 3GCR *E. coli* from January 2000 to April 2021 [8,20], one review of 3GCR-E in sub-Saharan Africa until 2018 [19], and one of multidrug-resistant Enterobacterales in high-income countries [18]. Second, we conducted supplementary direct PubMed searches to identify primary studies published between 1 January 2018 and 16 July 2026 that might not have been included in the systematic reviews (Search strategy in S2 appendix). Studies restricted to specific high-risk occupational groups (farmers, healthcare workers), residents of long-term care facilities, or returning travellers were excluded. We also excluded studies that did not report the number of colonised individuals or which did not use a bacterial culture medium selective for 3GCR-E to screen faecal samples, to ensure comparability between estimates. Urban and rural strata within the same study, and country within multi-country studies were treated as separate analytical rows (referred to as observations). Of 2509 articles identified from the supplementary PubMed search for studies published between 01 January 2018 and 16 July 2026, 145 were retained after title screening. Removing 27 articles already included in the systematic reviews and 8 country-specific articles that were covered by one multi-country article, 110 abstracts were screened. Of those, 65 were retained for full text appraisal, together with 75 studies from the systematic reviews. During full text appraisal of all 140 identified studies, 30 were excluded (Fig. 1). Study screening and selection were done by a single reviewer (BI) and data extraction was done by three reviewers (Bi, JdKE, BR), each extracting a subset of reports with consultation of a second reviewer in case of doubt about eligibility or extracted data (S3 PRISMA 2020 checklist).

**Figure 1.**
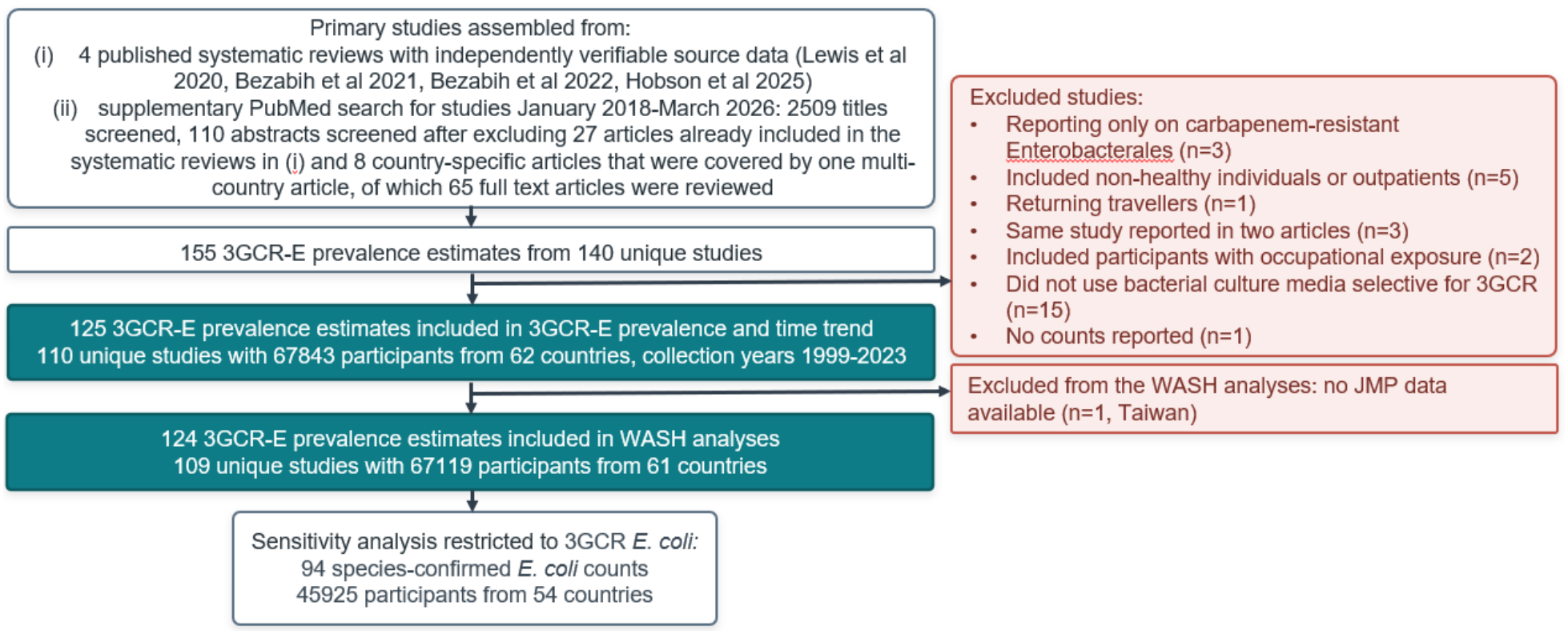
Flow diagram of the review process of studies reporting 3GCR-E colonisation in healthy populations.

### Outcome

Included studies used selective media supplemented with third generation cephalosporins (e.g. ChromID ESBL agar, CHROMagar ESBL, MacConkey agar supplemented with a third-generation cephalosporin, such as cefotaxime or ceftriaxone) as the detection step, which identifies phenotypic 3GCR including extended-spectrum beta-lactamase (ESBL) and ampC-mediated resistance. Detected pathogen (groups) could be Enterobacterales (order), Enterobacteriaceae (family) or *E. coli*. We therefore used 3GCR-E as the primary outcome descriptor, consistent with WHO GLASS and ECDC EARS-Net surveillance definitions. We used 3GCR-*E. coli* for the sensitivity analysis restricted to species-confirmed isolates.

### WASH exposures

We extracted national-level WASH estimates matched to each observation’s midpoint collection year, country, and setting, from the WHO/UNICEF JMP 2025 household database.[21] For each year between 2000 and 2024, JMP estimated by country and setting the proportion of the general population in each of five service levels on the drinking-water ladder (surface water, unimproved, limited, basic, and safely managed) and proportions in five levels of sanitation (open defecation, unimproved, limited, basic, and safely managed). Limited, basic, and safely managed services all use improved sources or facilities, designed to prevent contamination of water or contact with excreta. For drinking water, limited services mean collection takes more than 30 minutes per round trip (including queuing) and basic services require 30 minutes or less, while safely managed water is accessible on premises, available when needed, and free from faecal and priority chemical contamination. For sanitation, limited facilities are shared between households and basic facilities are not shared, while safely managed services additionally require that excreta are safely disposed of on site or transported and treated off site.

If the observation’s setting was mixed urban/rural without specified counts per stratum, not reported, or unknown, “total” country estimates were used, which are the population-weighted average of urban and rural. JMP derives annual estimates by linear regression on nationally representative household surveys such as Demographic and Health Surveys, Multiple Indicator Cluster Surveys, or population censuses. Each household belongs to a service level; service level proportions sum to 100%. Where JMP estimates were not available for a given year, we used the nearest available year for the same country. JMP had no data for Taiwan (excluded from WASH analyses). For Saudi Arabia, no sanitation data was available before 2013, so we linked 2013 sanitation coverage to a 2007 study. Safely managed drinking water coverage was not reported by the JMP for 24 (19%) of 124 observations with JMP data. We used multiple imputation to impute missing safely managed water coverage based on the proportion basic plus safely managed water coverage and on piped water coverage (S2 appendix). Safely managed sanitation coverage was not reported for 15 observations (12%). We estimated the coverage by applying the ratio of safely managed over basic coverage from the other urban-rural stratum within the same country and year (Rwanda, Pakistan, Spain, Peru) or, if that was also missing, that ratio from other countries in the same UN subregion, population-weighted (Botswana, Angola, Cameroon, Guatemala, Bolivia, Timor-Leste).

For each study observation, we calculated a population-weighted drinking water service-level score and a sanitation service-level score using estimates matched to the observation’s year, country, and setting. The score is the sum of the population proportion (*p*) at each service level multiplied by its corresponding service level (0 to 4).

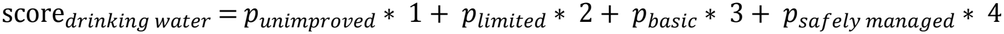

For drinking water, 0 corresponds to 100% surface water and 4 to 100% safely managed drinking water; for sanitation, 0 corresponds to 100% open defecation and 4 to 100% safely managed sanitation. The hygiene ladder was not used because systematic data are only available from 2017 onward.

### Antibiotic use

We added national antibiotic consumption, in defined daily doses per 1000 inhabitants per day (DID), to each observation for the study country and year, or the nearest year available. Estimates were obtained from three sources, in the following order of preference: Wang *et al* (supplementary table S5; 77 observations; 2010-21),[22] WHO GLASS (2016–22; 7 observations),[23] or Browne *et al* (41 observations; 2000-18).[24] GLASS estimates of Tanzania in 2017 and Kenya in 2018 were potential outliers (≥1.5 SD difference from the 5-year mean); we used Browne *et al* estimates instead.

### Statistical analysis

#### Temporal trend in 3GCR-E prevalence

We described the prevalence of 3GCR-E faecal colonisation (median, interquartile range) and the distribution of the JMP water and sanitation ladders by UN M49 subregion. We mapped median 3GCR-E prevalence by country using public-domain base map data from naturalearthdata.com, in an Equal Earth projection. To quantify the temporal trend, we modelled 3GCR-E prevalence as a function of study year, adjusted for subregions to account for differences in baselines. We used population-averaged generalised estimating equations (binomial distribution, logit link), clustering observations by country to account for within-country correlation. All observations were weighted equally, and temporal trends were expressed as odds ratios (ORs) per year. We fitted continent-specific models to assess temporal trends within each continent and included a quadratic term for study year to assess non-linearity.

To compare subregions at a common time point, we estimated each subregion’s prevalence in 2015 and projected it to 2025 using the same model, allowing the year slope to differ by continent. Projections assume the recent trend, linear on the log-odds scale, continues. Projections do not account for saturation or policy effects.

#### Association between 3GCR-E colonisation and WASH

We modelled the association between 3GCR-E colonisation and drinking-water and sanitation service levels using beta-binomial mixed-effects regression. For each observation, the outcome was the number of participants colonised with 3GCR-E out of the total number sampled. Models were adjusted for study year, country-level antibiotic consumption, and setting (urban, rural, or mixed/non-specified), with random intercepts for country and subregion to account for geographical clustering. Models were fitted within a Bayesian framework using weakly informative priors. Associations are reported as adjusted odds ratios (aOR) with 95% credible intervals (CrI).

We assessed the associations in two ways: First, we assumed that each step up the service ladder has the same effect and we estimated the change in odds of 3GCR-E colonisation associated with the entire population moving up one drinking water or sanitation service level. Second, to examine whether associations differed between service levels, we modelled the population proportion at each service level, using safely managed services as the reference category. From this model, we estimated the aOR associated with 10% of the population moving from one service level to the next and estimated absolute differences in 3GCR-E prevalence at baseline prevalences of 20% and 40%. Models including safely managed drinking water coverage were fitted separately in each of the 20 imputed datasets and combined using Rubin’s rules. A complete-case analysis restricted to observations with directly observed safely managed water coverage was done as a sensitivity analysis.

In a pre-specified sensitivity analysis, we repeated the drinking water and sanitation models using species-confirmed 3GCR *E. coli* as the outcome. This checked that associations were not an artefact of pooling across species. No study protocol or statistical plan were published or registered.

All analyses were performed in R 4.4.2 using packages sf, rnaturalearth, geepack, brms, and posterior.

### Use of AI disclosure

We used Claude (Anthropic; model Sonnet 5 and Opus 4.8) to develop the PubMed search strategy, to extract keywords and order study titles and abstracts by likelihood of in- or exclusion, to assist title and abstract screening, to develop the data extraction table, and to link JMP and antibiotic use data. Authors subsequently verified, corrected, and validated title and abstract screening and linked JMP and antibiotic use data. Data extraction from full text articles was done by the authors. We also used it to assist drafting code for the statistical analysis in R, but code was run, corrected and validated by authors. Authors retain responsibility for the final manuscript.

### Ethics statement

No ethics approval or permits were required or sought. This is a secondary analysis of aggregate data already in the public domain: prevalence estimates from published studies, WHO/UNICEF JMP coverage estimates, and published national antibiotic consumption estimates. No individual-level data were collected or used, and no participants or communities were contacted. Ethics approval and consent for the original sample collection fall under the cited primary studies.

### Inclusivity in global research

Additional information regarding the ethical, cultural, and scientific considerations specific to inclusivity in global research is included in the Supporting Information (S4 Inclusivity in global research form).

## Results

### Study characteristics

The 125 observations with 3GCR-E prevalence estimates from 110 unique studies comprised 67,843 participants (median 334 per observation, IQR 141-534) in 62 countries (Fig. 1). Collection years spanned 1999–2023 (median 2014). Studies were conducted across all global regions, most frequently in Eastern Africa (18, 14.4%), Western Europe (16, 12.8%), Eastern Asia (15, 12.0%), and South-eastern Asia (14, 11.2%). Relative to population size, Southern Asia (9, 7.2%; about a quarter of the world’s population), Eastern Europe (2) and Northern America (2) were least represented. Observations were mostly urban (59, 47.2%), fewer rural (26, 20.8%) and unspecified or countrywide (40, 32.0%) settings.

### Water and sanitation coverage across subregions and settings

The median drinking water score was 3.73 (IQR 3.15–3.97) and the median sanitation score 3.26 (IQR 2.49–3.89). Of all populations across study settings, 68.2% had safely managed drinking water, 20.9% basic, 3.7% limited, 4.6% unimproved, and 2.6% surface water (Fig. 2A); 56.7% had safely managed sanitation facilities, 18.0% basic, 9.5% limited, 9.7% unimproved and 6.1% practiced open defecation (Fig. 2B). The proportion of safely managed water coverage was missing for 24 observations and imputed (S2 appendix).

**Figure 2.**
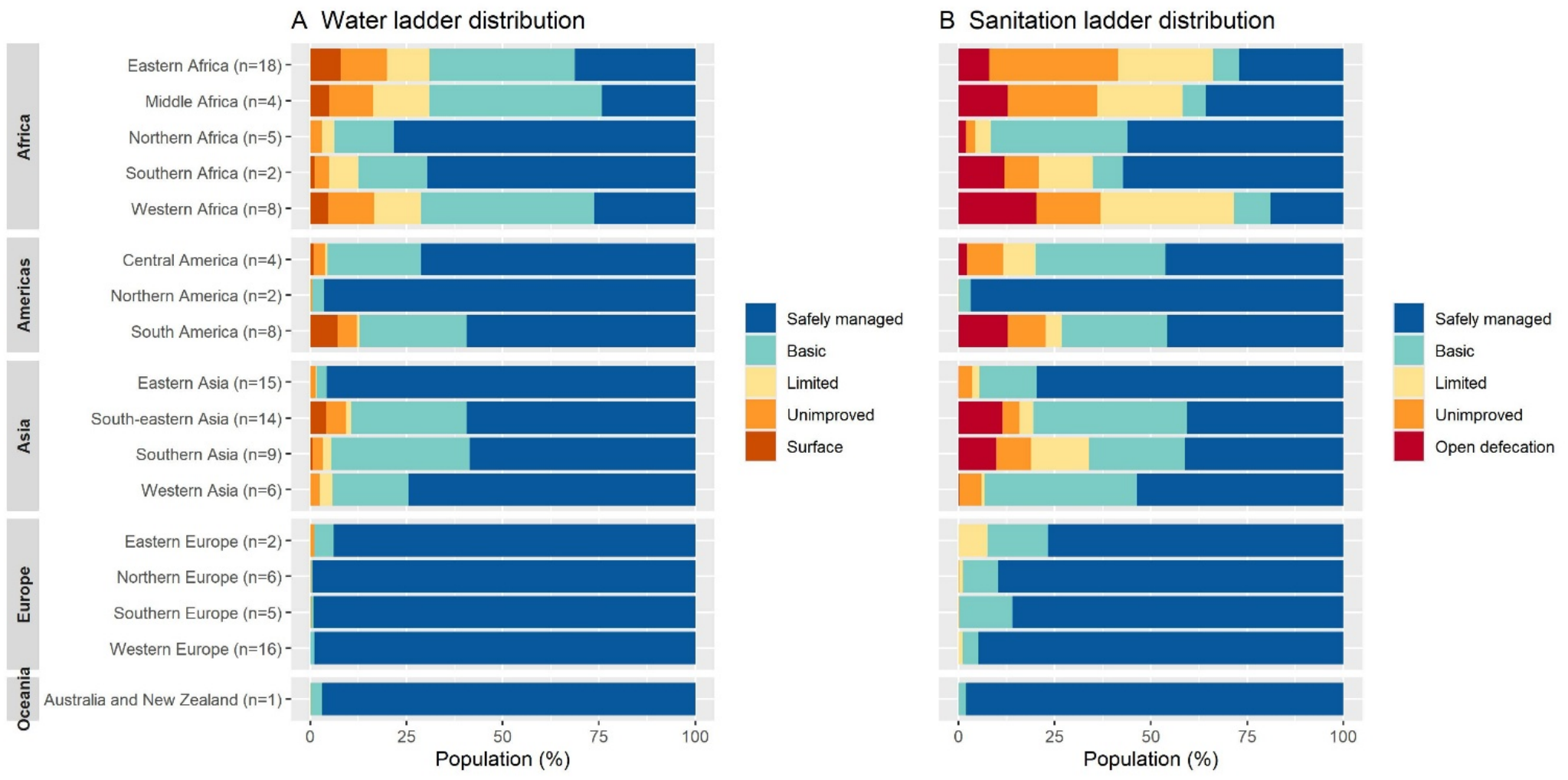
Distributions of JMP drinking water (A) and sanitation ladder (B) service level coverage across included studies and study years, grouped by subregion.

Over the analysed period, study countries’ median coverage of safely managed drinking water increased from 57.3% (IQR 20.8-94.4) in 2000 to 67.5% (IQR 32.5-98.4) in 2022, coverage of basic or safely managed water from 87.3% (IQR 59.0-99.1) to 94.5% (IQR 85.8-99.6). Safely managed sanitation increased from 29.0% (IQR 12.4-76.3) to 52.7% (IQR 27.6-91.0), and basic or safely managed sanitation from 68.2% (IQR 23.7-98.0) to 89.7% (IQR 60.4-98.7; S2 appendix). Rural study settings had median 32.0% safely managed water (IQR 13.1–62.2), urban settings had 88.1% (IQR 49.7–97.3; S2 appendix).

### Prevalence of 3GCR-E colonisation over time and across subregions

Median prevalence increased from 6.7% (15 observations; IQR 2.5–12.1) before 2010, 22.0% (98 observations; IQR 7.3–50.0) in the 2010s, to 34.4% (12 observations; IQR 17.1–43.3) during 2020–23 (OR 1.10 per year; 95% CI 1.05–1.16). Median prevalence was 43.8% (IQR 21.2–68.4) in rural and 28.3% (IQR 11.0–50.3) in urban study settings (aOR 1.23, 95% CI 0.78–1.93; S2 appendix).

Estimated 3GCR-E colonisation in 2015 ranged from 5.2% (95% CI 4.9–5.5) in Southern Europe to 53.6% (33.0–73.1) in South-eastern Asia (Table 1). Colonisation increased consistently and continuously in Africa (OR per year 1.10, 95%CI 1.03-1.18; quadratic term p=0.58), Europe (OR 1.11, 95%CI 1.04-1.18; p=0.11;) and the Americas (OR 1.19, 95%CI 1.02-1.39; p=0.88; Fig. 3B). In Asia, the increase flattened from OR 1.20 (95%CI 1.08–1.32) per year before 2015 to OR 1.00 (95%CI 0.90–1.12) after (quadratic term p<0.01). Extrapolating each continent’s linear trend to 2025 projected prevalence of 13.2% (95%CI 8.1–20.9) in Southern Europe to 72.8% (43.3–90.4) in South-eastern Asia (Table 1).

**Figure 3.**
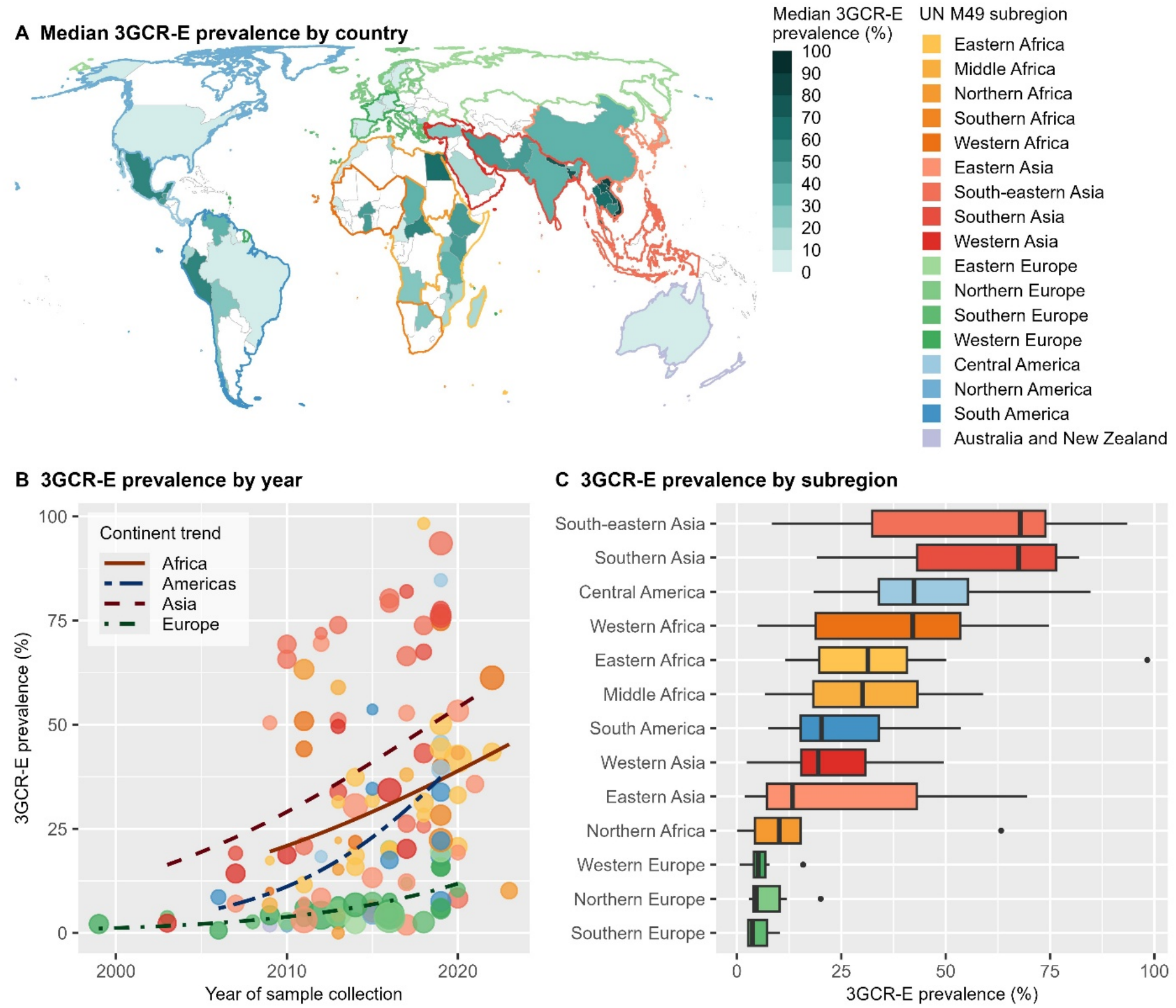
Prevalence of faecal colonisation with third-generation cephalosporin-resistant Enterobacterales (3GCR-E) in healthy community populations, 1999-2023. (A) Median 3GCR-E prevalence across observations, by country; white: no observations. Base map: Natural Earth. (B) Prevalence by year of sample collection; each point is one observation, and point size increases with the number of participants. Lines show continent-level trends (generalised estimating equations, clustered by country; no trend of Oceania because it had a single observation). (C) Prevalence by subregion (with at least three observations). Boxes show medians and interquartile ranges.

**Table 1.** Time-standardised prevalence of faecal colonisation with 3GCR-Enterobacterales in 2015 (interpolation within observed data) and 2025 (projection).

| **Subregion** | **n** | **Adjusted prevalence 2015<br>% (95% CI)** | **Projection 2025<br>% (95% CI)** |
|---|---|---|---|
| South-eastern Asia | 14 | 53.6 (33.0–73.1) | 72.8 (43.3–90.4) |
| Southern Asia | 9 | 52.6 (39.2–65.6) | 72.3 (54.3–85.1) |
| Central America | 4 | 41.9 (30.7–53.9) | 69.4 (28.7–92.7) |
| Middle Africa | 4 | 35.3 (20.0–54.4) | 59.8 (34.6–80.8) |
| Western Africa | 8 | 33.8 (18.7–53.0) | 57.9 (37.2–76.2) |
| Western Asia | 6 | 29.3 (20.7–39.8) | 48.0 (23.1–74.0) |
| Eastern Africa | 18 | 28.4 (22.9–34.7) | 51.4 (35.5–67.1) |
| Eastern Asia | 15 | 24.0 (11.1–44.3) | 42.4 (20.8–67.4) |
| South America | 8 | 22.2 (13.4–34.5) | 47.6 (17.7–79.4) |
| Northern Africa | 5 | 21.7 (4.3–63.2) | 42.6 (10.7–82.2) |
| Northern Europe | 6 | 8.2 (5.0–13.3) | 20.4 (8.8–40.3) |
| Western Europe | 16 | 6.7 (4.7–9.6) | 17.0 (8.0–32.5) |
| Southern Europe | 5 | 5.2 (4.9–5.5) | 13.2 (8.1–20.9) |

### Associations between 3GCR-E colonisation and drinking water or sanitation coverage

Drinking water and sanitation service level-scores were strongly correlated across settings (r=0.93; Fig. 4D), therefore we considered water and sanitation in two separate models. 3GCR-E colonisation decreased both with increasing drinking water and sanitation scores (Fig. 4). It was not associated with antibiotic use (Fig. 4C, aOR 0.98, 95% CrI 0.77–1.24, per 10 DDD/1000 inhabitants/day). A mean one-level higher score was weakly associated with lower odds of 3GCR-E colonisation for drinking water (aOR 0.90, 95% CrI 0.54–1.51) and sanitation (aOR 0.82, 0.56–1.25; Fig. 5). However, 3GCR-E colonisation decreased with a transition from basic to safely managed water (aOR 0.86, 0.74-0.99) and basic to safely managed sanitation (aOR 0.79, 0.70-0.90). A shift of 10% of the population from basic to safely managed water was associated with 2.3 percentage points (pp, 95% CrI 0.1-4.4) lower colonisation prevalence at a baseline of 20%, or 3.6 pp (0.2-6.9) lower prevalence at a baseline of 40%. The same shift for sanitation was associated with 3.5 (1.7-5.2) and 5.5 pp (2.6-8.3) lower prevalence, respectively. A transition from unimproved to limited sanitation was associated with higher 3GCR-E colonisation (aOR 1.32, 1.05-1.69). The rural–urban difference in 3GCR-E colonisation disappeared after adjusting for differences in safely managed water coverage (aOR 1.03, 95% CrI 0.58–1.87).

**Figure 4.**
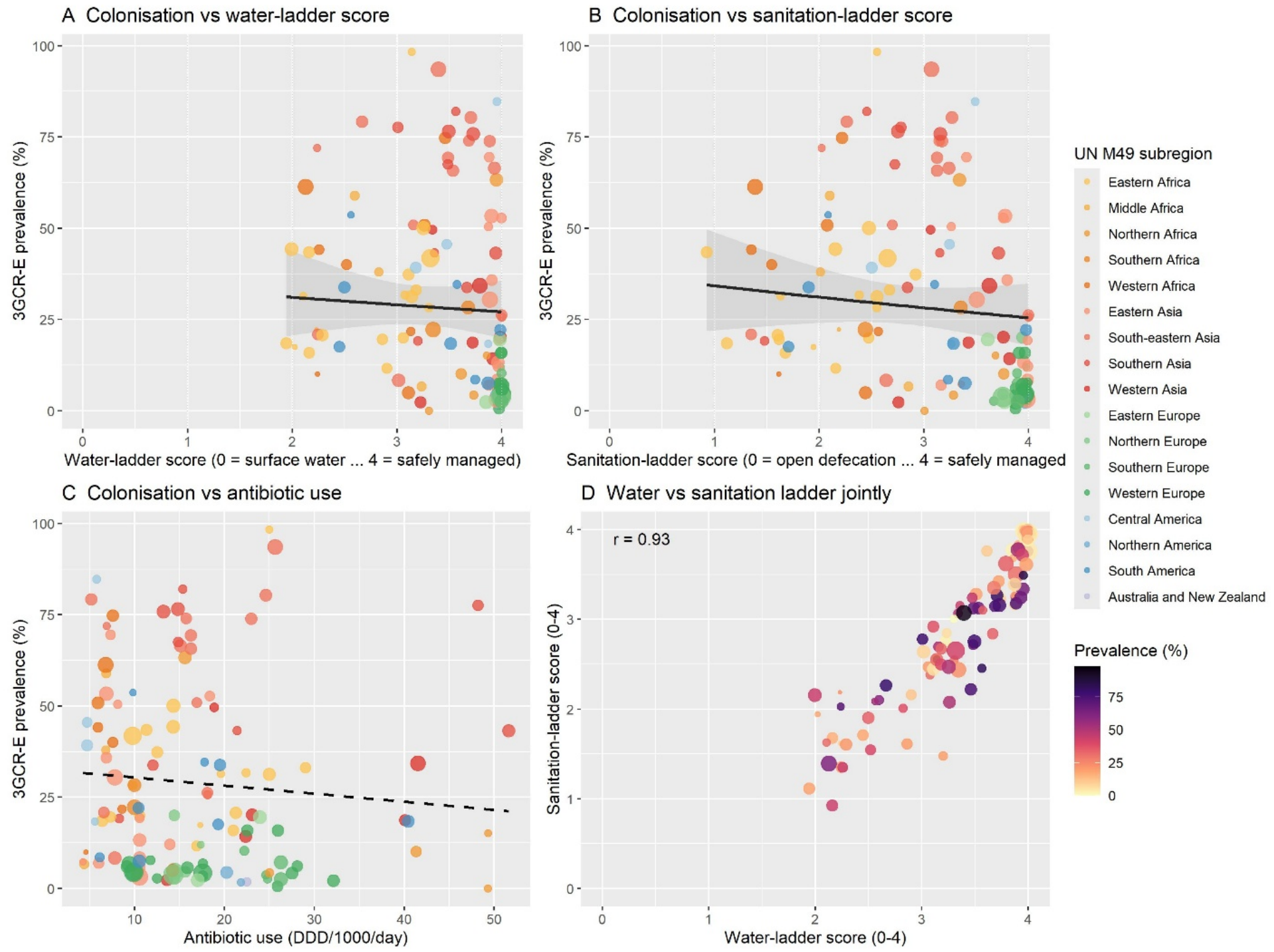
Prevalence of 3GCR-E colonisation in relation to the WASH ladders and antibiotic use. Each point is one study observation with linked JMP data (n=124), sized proportionally to √N and, in panels A– C, coloured by UN M49 subregion. (A) Prevalence against the population’s drinking water service level-score (0=surface water to 4=safely managed). (B) Prevalence against the sanitation service level-score (0=open defecation to 4=safely managed). In A and B, solid lines show the fitted prevalence from a binomial regression (GEE with country-clustered robust standard errors) with shaded 95% confidence intervals. (C) Prevalence against national antibiotic consumption (defined daily doses per 1000 inhabitants per day); the dashed line is an unweighted linear fit. (D) Water against sanitation service level-score, with points coloured by prevalence.

**Figure 5.**
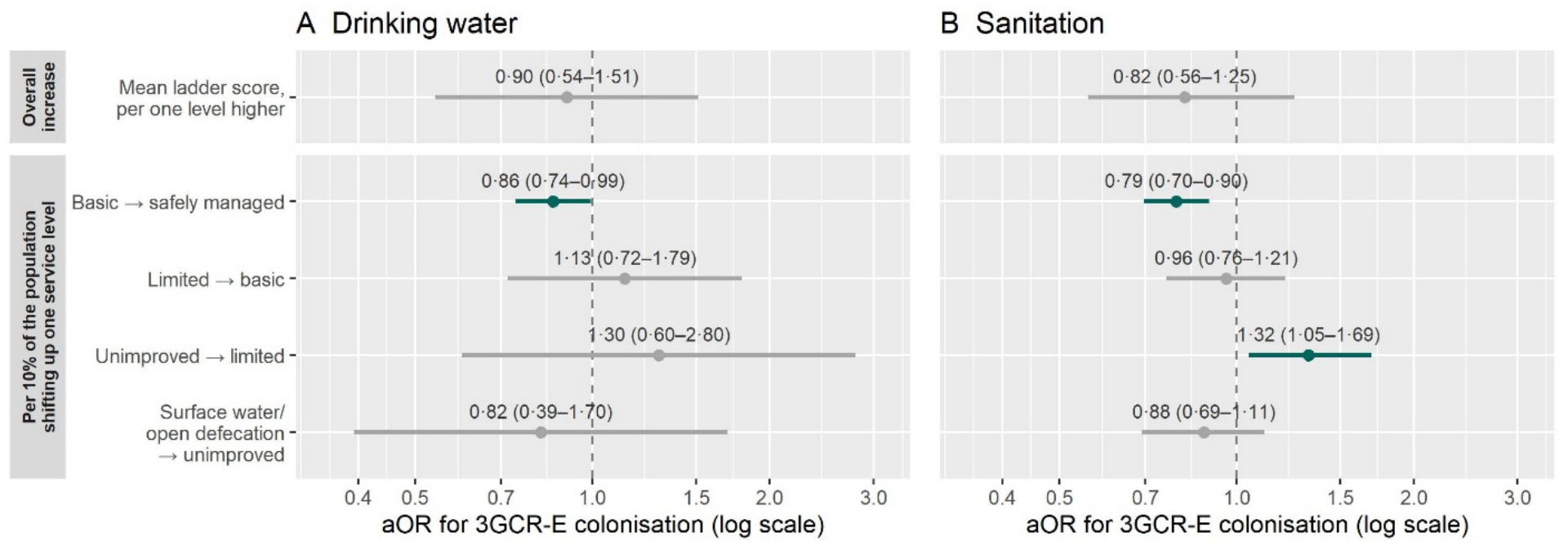
Changes in 3GCR-E colonisation by drinking water (A) and sanitation (B) service level. Top row: aOR per one-level higher ladder score (0–4). Other rows: aOR for a shift of 10% of the population from one service level to the next higher one, estimated with safely managed services as the reference level. Points are pooled posterior means with 95% credible intervals (CrI) on a logarithmic scale. Bayesian beta-binomial mixed models with random intercepts for country and subregion, adjusted for study year, urban/rural setting and antibiotic use, pooled over 20 imputations of missing safely managed water coverage.

### Sensitivity analysis limiting to 3GCR *E. coli* as the outcome

Among 94 observations reporting species-confirmed 3GCR *E. coli* counts and linked to WASH data, median 3GCR *E. coli* prevalence was 18.4% (IQR 6.6–39.3), compared to 20.0% (IQR 7.0–44.2) among all 3GCR-E. The associations between one step up the water ladder and lower colonisation (aOR 0.81, 95% CrI 0.47–1.37) or one step up the sanitation ladder (aOR 0.75, 95% CrI 0.49–1.15) were consistent with the primary analysis. A 10-percentage-point shift from basic to safely managed sanitation was associated with an OR of 0.78 (95% CrI 0.68–0.88) and for water 0.86 (0.73–1.01).

## Discussion

Lower community 3GCR-E colonisation was associated specifically with populations transitioning from basic to safely managed drinking water and sanitation, not with improvements between lower WASH service levels. Moving 10% of a population from basic to safely managed services was associated with 5.5 percentage points lower colonisation prevalence for sanitation and 3.6 percentage points for drinking water, at a 40% baseline. This may be because faecal–oral transmission pathways persist at lower service levels, such as contaminated water stored at home, shared or poorly contained sanitation, and environmental contamination, and are only largely interrupted once services are safely managed. Because gut colonisation is a precursor of endogenous 3GCR-E infection, a sustained reduction in community carriage would be expected to translate into fewer invasive 3GCR-E infections.[25,26]

These findings are consistent with empirical and ecological studies examining poor WASH infrastructure as a driver of AMR colonisation, contributing to the global burden of AMR. An ecological study linking antibiotic resistance gene abundance in human faecal metagenomes to community-level WASH coverage found a stronger effect of improved sanitation than water alone.[27] At household level in Malawi, high 3GCR-E colonisation in humans, animals, and the broader environment was associated primarily to inadequate sanitation which drives environmental contamination, not to antibiotic use, which was low and showed no association with colonisation.[11] In urban Kenya, *E. coli* strains were frequently shared between household members and their stored drinking water, but rarely between humans and animals. Households with contaminated stored water had higher human-to-human sharing of resistant strains, consistent with safely managed drinking water being relevant to limit transmission of resistant Enterobacterales.[28]

Using all five levels of the JMP drinking water and sanitation ladders allowed to investigate the level at which colonisation can be limited. Nevertheless, associations between colonisation and transitions between the lower service levels were estimated imprecisely, and the association between higher prevalence and the transition from unimproved to limited sanitation is difficult to explain biologically and may reflect chance among multiple transitions, or residual confounding. Certain transmission pathways can be largely absent from national WASH metrics: in rural Burkina Faso, livestock faeces were ubiquitous in household courtyards, 45% of young children were observed ingesting soil, and handwashing was poor.[29] A cluster-randomised trial in rural Bangladesh found that combined water treatment and handwashing reduced *E. coli* contamination of stored drinking water by 62% but had no effect on contamination of child hands, food, soil, ponds, or flies.[14] In another trial in urban Bangladesh, in-line chlorination of drinking water reduced childhood diarrhoea and antibiotic use but not faecal carriage of ESBL *E. coli*, around 65%.[15] Point-of-use water interventions can interrupt a single transmission pathway while leaving other faecal–oral transmission pathways intact. Similarly, in a meta-analysis of 124 WASH intervention studies on childhood diarrhoea, the effect was larger at higher service levels, but none of the interventions delivered safely managed services.[30] Persistent environmental contamination, driven by open defecation, animal faecal exposure and limited community-level sanitation coverage, suggests that household WASH measures alone are unlikely to disrupt transmission without population-wide access to safely managed drinking water and sanitation infrastructure. The diverse and high level of exposure to Enterobacterales in communities at the lowest levels of the WASH ladder may explain why improvements between these lower rungs were not associated with a reduction in 3GCR-E colonisation.

We analysed several potential factors that could contribute to 3GCR-E colonisation beyond WASH factors. 3GCR-E colonisation was higher in rural than in urban settings, but the difference was attenuated after adjusting for safely managed drinking water coverage, suggesting that differences in WASH conditions partly explain observed rural–urban variation. National antibiotic consumption was not associated with colonisation, potentially reflecting limitations of aggregated defined-daily-dose data, which do not capture the timing, type or route of antibiotic exposure and may underestimate informal antibiotic use.[31,32]

3GCR-E prevalence increased in all continents and remained lowest in Europe. South-Eastern and Southern Asia had the highest prevalence, although the increase in Asia flattened after 2015. Studies from Northern America and Australia and New Zealand were too few to analyse trends. Water and sanitation coverage are intertwined with economic development: across study settings, each ladder correlates with national GDP per capita. However, WASH improvements do not inevitably follow economic development. Despite gains in access to safely managed water and sanitation between 2000 and 2022, WASH indicators remained lower than in countries with comparable socioeconomic conditions two decades earlier, highlighting the need to prioritise WASH explicitly in public health policy.[33]

Several limitations affect interpretation. First, this is an ecological analysis: exposures are population-level (national or stratum JMP coverage and national antibiotic use), not measured in the individuals in whom faecal colonisation was tested. Consequently, observed associations reflect population-level relationships and cannot establish individual-level associations or causal effects. Second, water, sanitation and average income are strongly correlated at the population level, so we cannot entirely disentangle their independent contributions. Third, some ladder values were inter- or extrapolated based on the nearest year with data available, or on the national total if a rural-urban breakdown was missing. Fourth, most observations came from settings with relatively high WASH service levels, resulting in limited representation of lower service levels and reduced precision in estimating associations across the lower levels of the JMP ladders. Safely managed water coverage was imputed for 24 of 124 observations, which had lower coverage and higher 3GCR-E prevalence than observations with directly reported values. Imputation is likely to be less accurate in such low-coverage settings, although imputation contributed little to overall uncertainty. Fifth, national antibiotic use estimates came from three sources with different methods and may contain measurement errors. Sixth, detection methods varied across studies, and most surveys measured phenotypic 3GCR. We did exclude studies that did not use 3GCR-selective bacterial culture media, because the prevalence of 3GCR in any Enterobacterales isolate is not comparable to the prevalence of at least one 3GCR Enterobacterales in a faecal sample as detected when using 3GCR-selective media. Finally, temporal changes in surveillance intensity and JMP estimation methods may also contribute period effects not fully accounted for by adjustment for calendar year. Despite these limitations, findings were consistent across sensitivity analyses and are biologically plausible, considering the potential for direct faecal–oral transmission of resistant bacteria and indirect pathways such as limited WASH conditions resulting in enteric infections and subsequent antibiotic use.

In summary, findings support prioritising progress towards safely managed water and sanitation within national AMR action plans, and considering AMR prevention within water and sanitation programs and policies. Progress towards SDG 6 and towards AMR control within SDG 3, the proportion of 3GCR *E. coli* bloodstream infections, could be pursued and monitored jointly. To control AMR, WASH investments should aim beyond basic services and target safely managed water and sanitation, alongside antimicrobial stewardship.

## Data Availability

The primary studies database (Excel) and R analysis script are available on a GitHub repository: https://github.com/ingelbeen/WASH_3GCREcolonisation. The database includes all study-level covariates, JMP WASH, and antibiotic use estimates.

